# Non-O ABO Blood Group and Risk of Chronic Thromboembolic Pulmonary Hypertension: A Two-Stage Case-Control Genome-Wide Association and Mendelian Randomization Study in Han Chinese

**DOI:** 10.64898/2026.12.08.26370011

**Authors:** Suqiao Yang, Xiaoxi Chen, Xinying Yue, Jiayu Liu, Kan Zhai, Ran Miao, Han Jia, Xuanyu Zhang, Tuguang Kuang, Juanni Gong, Yidan Li, Jianfeng Wang, Xiaojuan Guo, Yuanhua Yang

## Abstract

**Background:** Chronic thromboembolic pulmonary hypertension (CTEPH) is a late complication of pulmonary embolism whose genetic basis is defined mainly in Europeans. ABO, which determines plasma von Willebrand factor and factor VIII, has been associated with CTEPH, but whether this reflects blood group O is unknown.

**Methods:** We genotyped 323 cases and 667 controls on two arrays; after quality control, 222 cases and 368 controls entered the discovery phase and 100 cases and 294 the validation phase. Variants with P < 1 × 10⁻³ were validated with Bonferroni correction (1.57 × 10⁻⁴). Blood group O was defined by rs8176719 and analysed jointly with rs657152. Two-sample Mendelian randomization (MR) examined four circulating traits.

**Results:** The non-O allele was more frequent in cases than in controls (0.538 vs 0.448; OR 1.44 per allele, 95% CI 1.13-1.83; P = 0.0028), and carriage of any non-O allele gave an OR of 1.59 (1.08-2.36) versus O/O. rs657152, in near-complete linkage disequilibrium with the O-defining deletion (r = 0.97), gave an almost identical estimate (OR 1.48 per A allele; P = 1.2 × 10⁻³) and was reproduced in the validation phase (OR 2.08, 1.48-2.94). A *PIK3AP1* variant reached P < 5 × 10⁻⁸ only in the combined analysis. In MR, genetically predicted mean corpuscular hemoglobin, HDL free cholesterol ratio and apolipoprotein A1 were associated with higher odds of CTEPH.

**Conclusions:** In Han Chinese, the ABO association with CTEPH is explained by blood group: non-O individuals have about 60% higher odds than O/O, a determinant shared across ancestries.

## INTRODUCTION

Chronic thromboembolic pulmonary hypertension (CTEPH) is a severe, life-threatening disease resulting from incomplete resolution of pulmonary thromboemboli and subsequent vascular remodeling and hypertrophy, and eventually right heart failure^1–3^. Beyond well-recognized coagulation-fibrinolysis dysfunction, inflammatory and immune disorders, and abnormal angiogenesis^4,5^, the inherited component of CTEPH has begun to be defined: a genome-wide association study (GWAS) of 1,907 European patients identified *FGG*, *ABO*, *HLA-DRA*, *TSPAN15*, *F2*, *SLC44A2* and *F11* as susceptibility loci, and genetic correlation analysis placed CTEPH closer to pulmonary embolism than to idiopathic pulmonary arterial hypertension^6^. A whole-genome-sequencing analysis of 712 Chinese patients with CTEPH and 2,952 controls has since identified *ABO* and *FGG* as susceptibility loci in this population^7^. The most consistently replicated of these loci, *ABO*, is also the strongest genetic determinant of plasma von Willebrand factor (VWF) and factor VIII (FVIII) concentrations^8,9^, which places it at the interface between inherited susceptibility and the hemostatic phenotype that underlies venous thromboembolism (VTE). The strongest signal at ABO in the European GWAS was an intronic variant, rs687289, which tags the locus rather than the O-defining deletion^6^.

Whether the same loci operate in Asian populations has been less clear. In East Asians, genetic evidence came, until recently, from candidate-gene studies, which reported associations with interleukin-8 upregulation, angiotensin-converting enzyme polymorphism, a fibrinogen-α insertion polymorphism and *ABO*-related variants^10–13^; such designs interrogate a handful of preselected variants, cannot survey the genome and have not been consistently replicated. In the Chinese whole-genome analysis, the signals at *ABO* and *FGG* were confined to patients with a history of VTE and were absent in those without; no independent East Asian cohort has yet examined the finding, and that analysis did not ask whether the signal at *ABO* is attributable to blood group O itself. Conventional observational studies, in turn, cannot distinguish whether a circulating trait is a cause or a consequence of established CTEPH.

Genomic epidemiology, and Mendelian randomization (MR) in particular, uses germline variants as instrumental variables and is therefore less susceptible to confounding and reverse causation than conventional observational analysis. In pulmonary arterial hypertension, MR has been applied to serum metabolites, to lipid-lowering drug targets and to serum uric acid^14–16^; genetically proxied inhibition of NPC1L1 and PCSK9 was associated with a higher risk of pulmonary arterial hypertension, whereas inhibition of APOB was associated with lower risks of pulmonary embolism and pulmonary heart disease^15^.

Several circulating traits linked to CTEPH in observational studies are plausible mediators of the phenotype: erythrocyte indices, lipoproteins and bilirubin. Each, however, is strongly influenced by the disease itself—hemoglobin and red cell indices rise with chronic hypoxemia, lipoproteins fall with right heart failure and cardiac cachexia, and bilirubin rises with hepatic congestion—so that observational associations are difficult to interpret. Because germline genotypes are fixed at conception, MR is largely immune to this form of reverse causation and can indicate whether a trait lies upstream of disease; it has not, to our knowledge, been applied to these hematological and metabolic traits in CTEPH.

Three gaps therefore remain for CTEPH. First, the available GWAS data are almost exclusively European, and the one genome-wide dataset so far reported from East Asia awaits confirmation in an independent cohort and at the level of individual variants. Second, the variants reported at *ABO* are intronic tags in linkage disequilibrium with the O allele, and no study has asked whether the association is attributable to blood group O itself. Third, previous MR analyses in pulmonary hypertension examined single exposures in isolation, without reference to the loci implicated by GWAS in the same population. A design that combines population-specific genotyping with MR of candidate circulating traits in the same ancestry group is needed to connect inherited susceptibility to measurable intermediate phenotypes.

We therefore performed an independent two-stage case-control genome-wide association study in Han Chinese, surveying 743,722 variants without preselection, with three aims: to test whether the European susceptibility loci replicate in an independent Han Chinese cohort; to determine whether the *ABO* signal is explained by the O/non-O blood group polymorphism rather than by a tagging variant, a question that the existing genome-wide data do not address; and to evaluate, by two-sample MR, whether genetically predicted erythrocyte, lipoprotein and bilirubin traits are associated with CTEPH risk.

## METHODS

### Data Availability

The genotype data and summary statistics generated in this study are deposited in the National Genomics Data Center (NGDC) under accession No. PRJCA014898 and will be released on publication; participant-level data are available from the corresponding author on reasonable request. The full statement appears at the end of the article.

### Patients

In this two-stage case-control study, participants were selected from the inpatient wards of Beijing Chao-Yang Hospital, Capital Medical University, Beijing, China, from 2011 to 2021, together with a concurrently enrolled database of healthy Han Chinese individuals^17,18^. Enrolment was consecutive rather than sampling from a defined source population; the flow of participants is therefore described by the numbers enrolled, excluded and analysed at each stage (Results and Figure 1) rather than by a record of non-participation. Within the discovery phase, cases and controls were frequency-matched on age and sex and were typed together in the same batches on the same array; the two groups were closely similar in age and sex (Table 1). In the validation phase, frequency matching was applied to age only: the SNP 6.0 array used at that stage had been discontinued by its manufacturer, so the number of samples that could be typed was set by the arrays still available rather than by the number of eligible patients, and the sex distribution of the two groups diverged (64.0% vs 86.7% male). Sex, age and the first two principal components were therefore included as covariates in every model at both stages.

**Figure 1.**
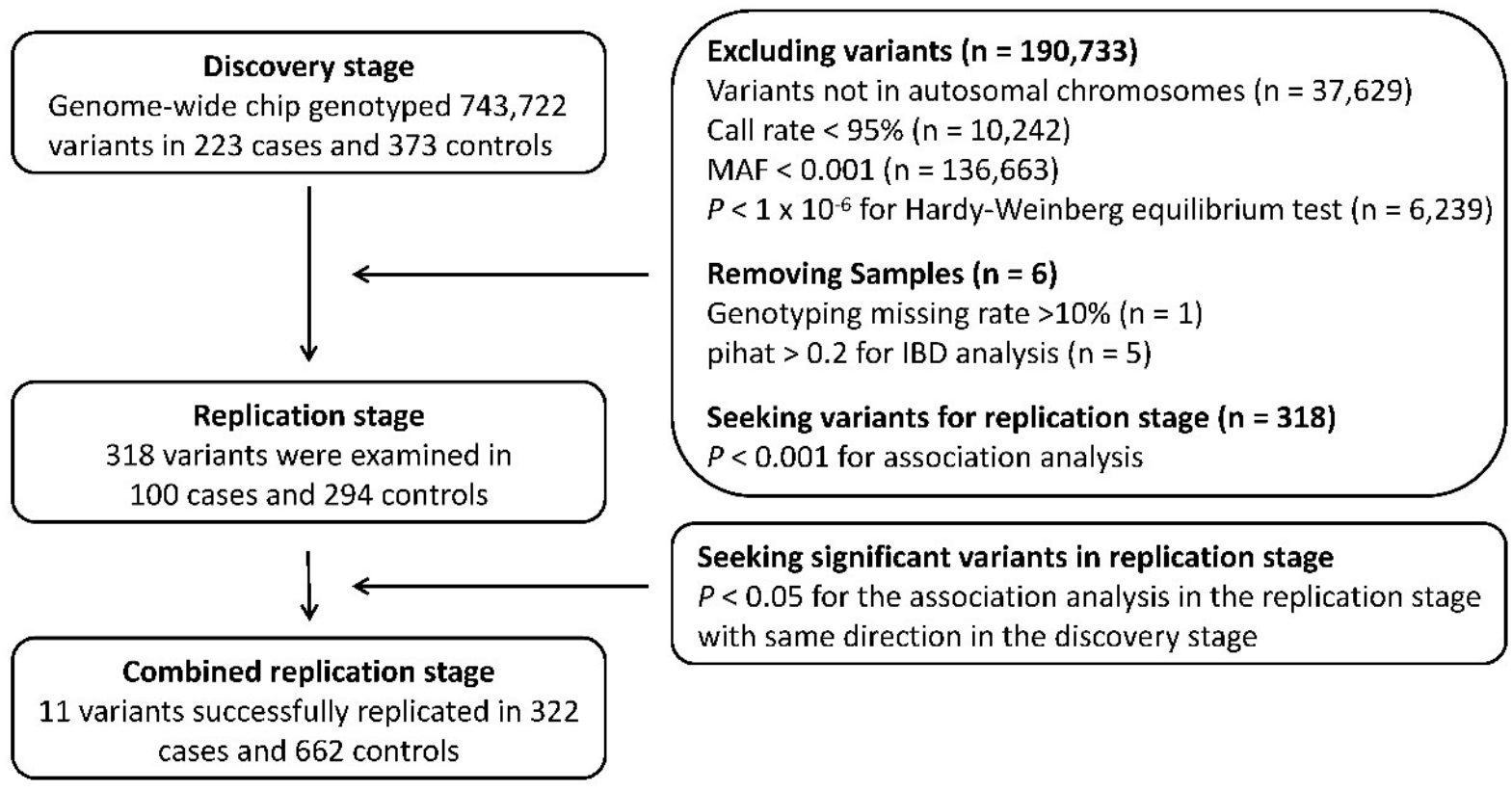
Flowchart of the procedure of the multistep genome-wide association study analysis.

**Table 1.** Baseline characteristics of CTEPH patients and controls.

|  | **Discovery phase** |  | **Validation phase** |  |
| Characteristic | CTEPH<br>(n=223) | Control<br>(n=373) | CTEPH<br>(n=100) | Control<br>(n=294) |
|---|---|---|---|---|
| Age (years) | 55.5±13.4 | 53.9±13.9 | 52.2±13.3 | 52.5±14.2 |
| Males | 110 (49.3%) | 182 (48.8%) | 64 (64.0%) | 255 (86.7%) |
| BMI (kg/m<sup>2</sup>) | 24.2±3.3 | -- | 24.4±3.9 | -- |
| RHC |  |  |  |  |
| MPAP (mmHg) | 50.1±11.2 | -- | 52.4±13.8 | -- |
| PVR (dyn.sec/cm<sup>5</sup>) | 952.8 (665.0, 1208.0) | -- | 960.0 (741.0, 1333.0) | -- |
| CO (l/min) | 3.88 (3.07, 4.46) | -- | 3.43 (2.76, 3.95) | -- |
| SvO<sub>2</sub> (%) | 60.7 (54.0, 68.0) | -- | 63.0 (56.1, 69.0) | -- |
| NT-proBNP (pg/ml) | 1835.0 (306.0, 2619.0) | -- | 1398.0 (540.8, 2929.0) | -- |
| 6MWD (m) | 362.3±101.7 | -- | 328.8±101.2 | -- |
| Echocardiography |  |  |  |  |
| SPAP (mmHg) | 89.0±22.1 |  | 90.0±20.0 |  |
| RAD (mm) | 48.9 (42.0, 56.0) | -- | 50.8 (46.0, 60.8) | -- |

Values are presented as mean ± standard deviation or median (interquartile range) or frequencies and proportions (%). Baseline characteristics are shown for all enrolled participants; after genotyping quality control, 222 cases and 368 controls were retained in the discovery phase and 100 cases and 294 controls in the validation phase. CTEPH=chronic thromboembolic pulmonary hypertension; BMI=body mass index; RHC=right cardiac catheterization; MPAP=mean pulmonary artery pressure; PVR= pulmonary vascular resistance; CO=cardiac output; SvO<sub>2</sub>=oxygen saturation of mixed venous blood; NT-pro BNP=N-Terminal pro-brain natriuretic peptide; 6MWD=6-min walking distance; SPAP=systolic pulmonary artery pressure; RAD=right atrial diameter.

CTEPH was diagnosed according to the 2015 ESC/ERS criteria: at least 3 months of effective anticoagulation, mean pulmonary arterial pressure ≥ 25 mmHg at rest and pulmonary arterial wedge pressure ≤ 15 mmHg, mismatched perfusion defects on lung scan, and specific diagnostic signs of CTEPH (such as ring-like stenoses, webs/slits and chronic total occlusions with pouch lesions, or tapered lesions) detected by the CT pulmonary angiogram, MRI, or conventional pulmonary angiography^19^. Patients with pulmonary hypertension caused by other conditions, including severe chronic lung disease, left cardiac insufficiency, hematologic disorders, systemic disorders, metabolic disorders, fibrosing mediastinitis, chronic renal failure or any other condition associated with pulmonary arterial hypertension, were excluded.

All controls were enrolled from the physical examination center during the same period. The control group consisted of healthy subjects without a history of venous thrombosis, tumor or thyroid disease and without medications known to affect coagulation function. Controls were not systematically screened by echocardiography or ventilation-perfusion imaging, so subclinical pulmonary vascular disease cannot be formally excluded.

A total of 223 cases and 373 controls were enrolled in the screening phase and 100 cases and 294 controls in the validation phase. Because genotyping, and not the availability of patients, was the binding constraint at both stages, the study size was set by the number of samples that could be typed rather than by a predefined power calculation, and every participant with DNA available within that capacity was included. This study was approved by the Ethical Committees of Beijing Chao-Yang Hospital, Capital Medical University (approval numbers 2009-1 and 2014BJYYEC-051-02). Written informed consent was obtained from the subjects or their legal guardians according to the Declaration of Helsinki.

### Genotyping

Genomic DNA was extracted from participants’ peripheral blood samples using the TIANGEN Genomic DNA Extraction Kit (TIANGEN Biotech, Beijing, China). All samples of cases and controls were genotyped with the Illumina Genome-Wide Asian Screening Array chip (Beijing Guoke Biotechnology Co, Ltd) during the initial screening phase and the SNP 6.0 array (Affymetrix, Inc) in the validation phase. Genotype calling was conducted using GenomeStudio 2.0 software (Illumina, San Diego, United States). Within each genotyping batch, cases and controls were processed together; the two phases used different arrays, were analysed separately at the genotype level, and were not merged into a single genotype dataset at any stage.

### Quality Control and Imputation

Systematic quality control filtering was carried out using PLINK software, version 1.90^20^. SNPs meeting any of the following criteria were excluded: (i) SNPs not mapped to autosomal chromosomes, (ii) SNPs with a call rate <95%, (iii) SNPs with a minor allele frequency (MAF) <0.001 and (iv) SNPs whose genotype distributions deviated significantly from Hardy-Weinberg equilibrium (*P* < 1.0×10^−6^).

One individual was excluded because he had a genotyping missing rate >10%, and five individuals were excluded for close relatives and genetic duplicates (pihat > 0.2). Principal component analysis (PCA) was applied to identify population outliers and to control for population stratification; the first two principal components were included as covariates in all association models (genomic inflation factor λ = 1.003; Supplemental Figure S1).

After quality control, 222 cases, 368 controls and 552,989 SNPs remained for analysis in the discovery phase. In the validation phase, the 318 variants with the smallest P values in the discovery phase (P < 1 × 10^−3^) were examined in the 394 validation samples; because a different array platform was used, genotypes for this phase were imputed genome-wide and the variants were extracted after allele concordance between the two phases had been checked. Variants reaching P < 0.05 with a direction of effect concordant with the discovery phase were then analysed in the pooled discovery and validation samples. Multiplicity was addressed with a Bonferroni threshold of 0.05/318 = 1.57 × 10^−4^, applied to the validation-phase P values, which are independent of the discovery data; because the 318 candidates are correlated through linkage disequilibrium, the effective number of independent tests is smaller and this threshold is therefore conservative. Imputation of the validation genotypes was performed on the Michigan Imputation Server (https://imputationserver.sph.umich.edu/index.html) with the 1000 Genomes Phase 3 v5 (GRCh37/hg19) East Asian reference panel.

### Statistical Analysis

In the two-stage analysis, logistic regression was used to compare cases and controls under an additive genetic model, with adjustment for sex, age and the first two principal components, implemented in PLINK v1.90. Genotypes and summary statistics have been deposited in the National Genomics Data Center (accession PRJCA014898). No variant reached conventional genome-wide significance (P < 5 × 10^−8^) in the discovery phase; a permissive screening threshold of P < 1 × 10^−3^ was therefore used to select candidates for validation, and Bonferroni correction for the 318 variants carried forward (α = 0.05/318 = 1.57 × 10^−4^) was applied to the validation-phase P values. Three genetic models (additive, dominant and recessive) were fitted, with the additive model prespecified as primary; because three models were tested for each variant, P values obtained under the dominant and recessive models are exploratory. Estimates based on both phases combined are also reported, but because the combined sample includes the discovery set these P values are not independent and are presented to summarize association rather than as confirmatory evidence. Manhattan and quantile-quantile plots were generated using the R qqman package (version 3.4.1). The inflation factor λ was calculated by dividing the mean of the lower 90% of the test statistics by the mean of the lower 90% of the expected values from a χ2 distribution with 1 degree of freedom. Linkage disequilibrium was computed from East Asian participants of the 1000 Genomes Project, and regional association plots were drawn with LocusZoom^21^.

### ABO Blood Group Inference

In each phase, the O allele was defined by the single-base deletion in exon 6 of *ABO* (rs8176719), which abolishes the glycosyltransferase activity that generates blood group A and B antigens. Genotypes were coded as the number of non-O alleles (0-2) and, separately, as the number of rs657152-A alleles. Association with CTEPH was tested by logistic regression under an additive model, and carriage of at least one non-O allele was compared with the O/O genotype. rs8176719 was not directly typed on the Affymetrix SNP 6.0 array, so both variants were taken from the genome-wide imputation of that phase; estimates from the validation phase are therefore reported as supportive rather than confirmatory. Linkage disequilibrium between the two variants was estimated as the squared correlation of allele dosages, and both variants were entered simultaneously in a conditional model. Hardy-Weinberg equilibrium was assessed in controls. Blood-group analyses were performed in Python 3.11 (Python Software Foundation, Wilmington, DE, USA).

### Mendelian Randomization Analysis

Building upon the GWAS findings, we further conducted a two-sample Mendelian randomization (MR) analysis to assess whether selected circulating biomarkers are causally related to CTEPH risk. Based on prior biological evidence and GWAS results, four exposures were investigated: apolipoprotein A1 (ebi-a-GCST90025955), total bilirubin (ukb-d-30840_irnt), mean corpuscular hemoglobin (MCH; ebi-a-GCST90002322) and the free cholesterol to total lipids ratio in medium high-density lipoprotein (HDL; met-d-M_HDL_FC_pct). Trait definitions, units and scaling are those of the source GWAS as deposited in OpenGWAS. Genetic instruments for these exposures were obtained from the IEU OpenGWAS database^22,23^, which provided single-nucleotide polymorphism (SNP) identifiers, effect/non-effect alleles, effect estimates, standard errors and P-values. Summary-level data for CTEPH were those of the discovery-phase case-control GWAS described above (222 cases and 368 controls of Han Chinese ancestry; 552,989 variants).

Instrumental variables (IVs) for each exposure were selected according to stringent criteria: (1) SNPs achieving genome-wide significance (P < 5×10⁻⁸); (2) linkage disequilibrium (LD) clumping (r² < 0.001 within a 10,000 kb window) to limit correlation between instruments; and (3) calculation of F-statistics, retaining only SNPs with F > 10 to minimize weak instrument bias. The number of instruments retained for each exposure is given in the footnote to Table 3. Effect estimates from the instrumental variables on both exposures and outcomes were harmonized, and palindromic SNPs were excluded.

The primary MR analysis was performed using the inverse variance weighted (IVW) method^24^. Complementary approaches included weighted median, weighted mode, and MR-Egger regression. To validate the robustness of causal estimates, we conducted comprehensive sensitivity analyses: (1) Cochran’s Q test to assess heterogeneity among IVs; (2) MR-Egger intercept test to evaluate potential horizontal pleiotropy; (3) leave-one-out analysis, to determine whether results were driven by any single influential variant; and (4) the MR-PRESSO global test, with outlier-corrected estimates where outliers were detected. Consistency across methods was taken to strengthen causal inference.

All MR analyses were implemented using R software (version 4.5.0) with the TwoSampleMR package (version 0.6.20).

## RESULTS

### Baseline characteristics of CTEPH cases and healthy controls

We performed a multi-stage GWAS of CTEPH in a Han Chinese population comprising 323 cases and 667 controls (322 cases and 662 controls after quality control); the study flow chart is shown in Figure 1. Clinical, serological and hemodynamic characteristics of the two phases are summarized in Table 1. At enrolment, the discovery phase comprised 223 CTEPH cases (110 males [49.3%]; mean age 55.5±13.4 years) and 373 healthy controls (182 males [48.8%]; 53.9±13.9 years); after genotyping quality control, 222 cases and 368 controls remained. The validation phase included 100 CTEPH cases (64 males [64.0%]; 52.2±13.3 years) and 294 controls (255 males [86.7%]; 52.5±14.2 years). The sex distribution differed between cases and controls in the validation phase (64.0% vs 86.7% male).

### Identification of genetic variants associated with CTEPH

Of the 743,722 variants genotyped in 223 CTEPH cases and 373 controls, 190,733 were excluded after quality control (Figure 1): 37,629 non-autosomal variants, 10,242 with a call rate <95%, 136,663 with MAF <0.001 and 6,239 deviating from Hardy-Weinberg equilibrium (P < 1.0 × 10^−6^); some variants met more than one criterion. The final dataset therefore comprised 552,989 successfully genotyped variants in 590 individuals. A quantile-quantile plot of observed versus expected χ2 test statistics showed no evidence for population stratification (genomic inflation factor λ = 1.003; Supplemental Figure S1). The GWAS identified 318 variants associated with CTEPH susceptibility at P < 1 × 10⁻³ (Figure 2). These 318 candidate variants were taken forward to the validation stage (100 CTEPH cases and 294 controls), of which 307 did not replicate at P < 0.05 and were not evaluated further. The strongest signal in the discovery phase, rs4764489 at 12p13.31 (P = 3.6 × 10⁻⁷), did not replicate (OR 1.09, P = 0.83) and is therefore not labelled in Figure 2; the variant at this locus carried into the combined analysis (rs7296048, 32 kb away) replicated only weakly (OR 1.98, P = 1.4 × 10⁻⁴).

**Figure 2.**
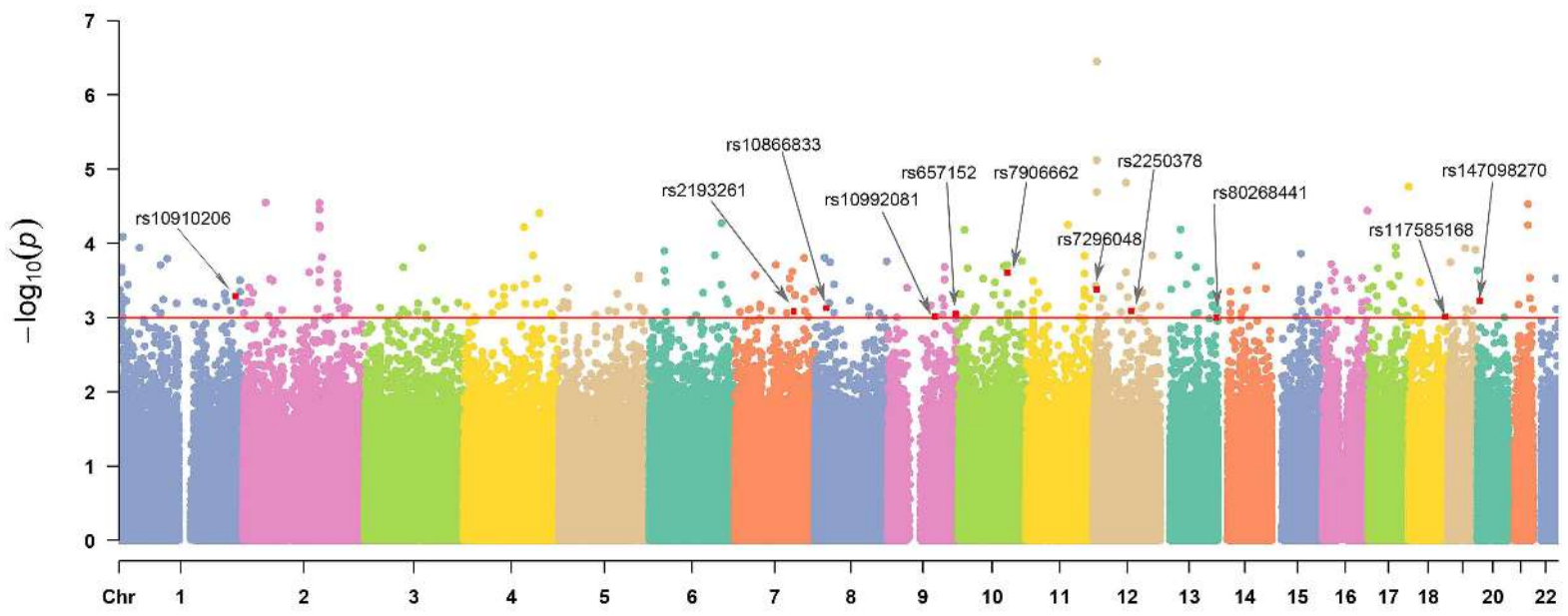
Manhattan plot for genome-wide SNPs associated with CTEPH. The y-axis represents the −log10 *P*-value obtained by logistic regression analysis (additive model) with adjustment for age, sex and the first two principal components; the red line indicates the screening threshold (P = 1 × 10⁻³) applied to select variants for replication; only the 11 variants that replicated and remained significant in the combined analysis are labelled.

### Verification of variants associated with CTEPH risk

The 11 variants that replicated at P < 0.05 in the validation phase were examined further in the combined sample. Logistic regression was performed under additive, dominant and recessive models. Two loci exceeded genome-wide significance (P < 5 × 10⁻⁸) in at least one genetic model in the combined analysis (Table 2), but only ABO also exceeded the Bonferroni-corrected threshold when the validation phase was analysed on its own (P = 2.9 × 10⁻⁵). rs657152, located at 9q34.2 in an intronic region of *ABO*, was associated with CTEPH (additive model: P = 4.59 × 10^−8^, OR 1.72, 95% CI 1.41-2.08; dominant model: P = 1.26 × 10^−6^, OR 2.18, 95% CI 1.60-3.00; recessive model: P = 4.41 × 10^−5^, OR 1.95, 95% CI 1.41-2.68); the locus has previously been associated with VTE^25^. On chromosome 9, 34 variants were in strong linkage disequilibrium with rs657152 (Figure 3A). A second variant, rs7906662, lies in an intron of *PIK3AP1* on chromosome 10 and was associated with lower odds of CTEPH (additive model: P = 1.52 × 10^−5^, OR 0.64, 95% CI 0.52-0.78; dominant model: P = 4.86 × 10^−8^, OR 0.46, 95% CI 0.35-0.61; recessive model: P = 0.323, OR 0.83, 95% CI 0.56-1.20) (Figure 3B). This gene encodes a docking protein required for phosphoinositide 3-kinase activation in platelets and B cells^26^. Its estimate in the validation phase was directionally concordant but only nominally significant (P = 0.027). The ABO signal was examined further in the blood-group analysis described below.

**Figure 3.**
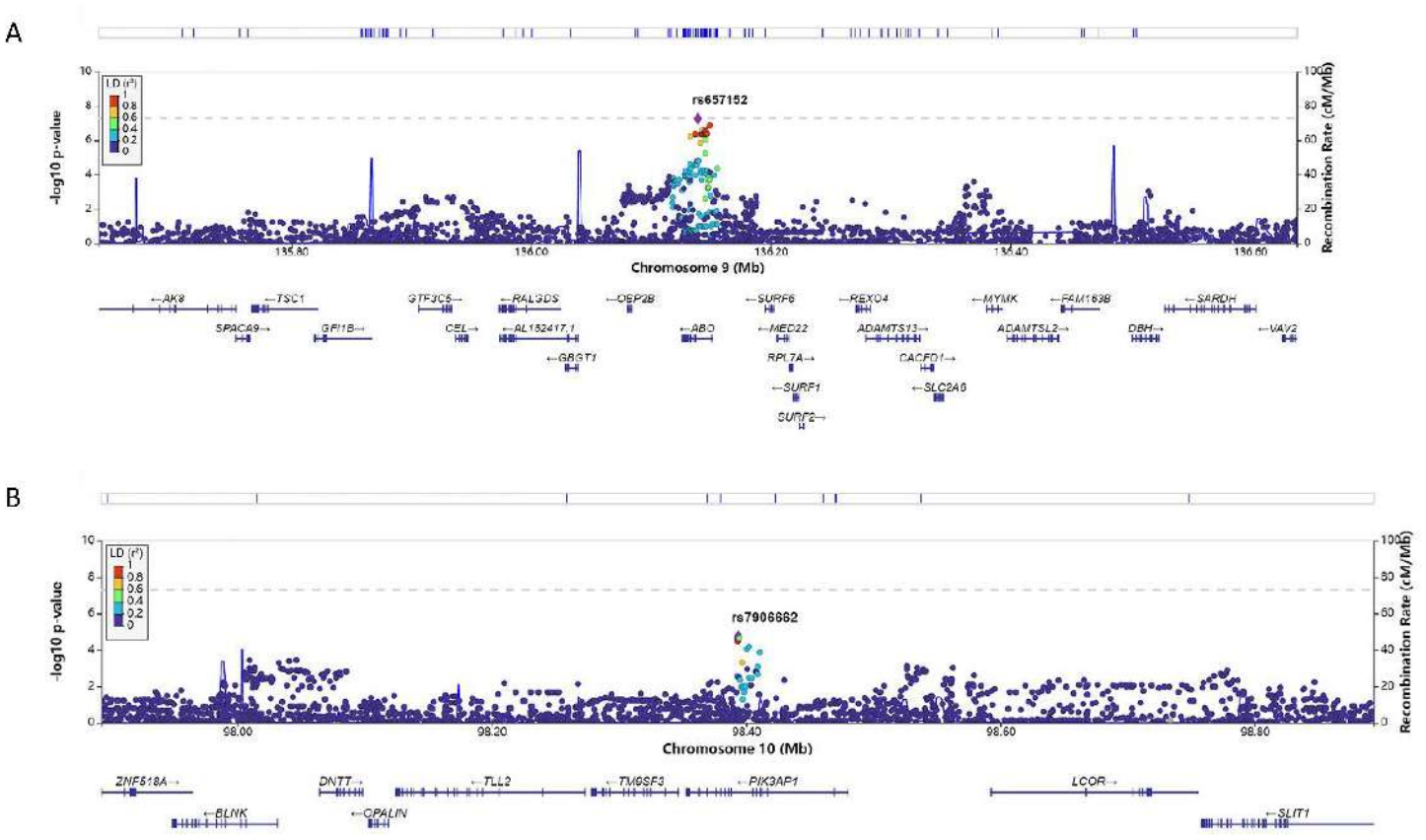
Regional association plots (A-B). Association results are shown for the analyzed SNPs with recombination rates in the loci associated with CTEPH at chromosome 9 (A) and chromosome 10 (B). The −log10 (P-values) (y-axis) of SNPs within the ±500 kb region centered on each marker SNP are presented according to the chromosomal positions of the SNPs (x-axis; NCBI Build 37). Purple diamonds represent the most significantly associated SNP (marker SNP) in the combined analysis. SNPs are colored according to their linkage disequilibrium with the marker SNP. Linkage disequilibrium values were based on the 1000 Genome Project Asian data. Blue lines represent the estimated recombination rates based on the 1000 Genome Project samples. Arrows depict genes in the regions of interest annotated from the UCSC Genome Browse.

**Table 2.** Variants associated with CTEPH risk under additive, dominant and recessive models in the combined analysis.

| **SNP** | **Chr:pos<br>(GRCh37)** | **EA/NEA** | **EAF** | **Additive model** |  | **Dominant model** |  | **Recessive model** |  |
|  |  |  |  | **OR (95% CI)** | **P** | **OR (95% CI)** | **P** | **OR (95% CI)** | **P** |
|---|---|---|---|---|---|---|---|---|---|
| rs657152 | 9:136,139,265 | A/C | 0.43 | **1.72 (1.41-2.08)** | **4.59 × 10<sup>−8</sup>** | 2.18 (1.60-3.00) | 1.26 × 10<sup>−6</sup> | 1.95 (1.41-2.68) | 4.41 × 10<sup>−5</sup> |
| rs2193261 | 7:117,478,028 | T/C | 0.32 | 1.60 (1.31-1.96) | 5.34 × 10<sup>−6</sup> | 1.92 (1.45-2.55) | 4.97 × 10<sup>−6</sup> | 1.66 (1.10-2.49) | 1.40 × 10<sup>−2</sup> |
| rs7906662 | 10:98,393,332 | C/T | 0.44 | 0.64 (0.52-0.78) | 1.52 × 10<sup>−5</sup> | **0.46 (0.35-0.61)** | **4.86 × 10<sup>−8</sup>** | 0.83 (0.56-1.20) | 3.23 × 10<sup>−1</sup> |
| rs10992081 | 9:94,511,959 | T/C | 0.06 | 0.27 (0.14-0.49) | 2.47 × 10<sup>−5</sup> | 0.26 (0.13-0.47) | 2.48 × 10<sup>−5</sup> | NA | NA |
| rs147098270 | 20:5,409,232 | G/A | 0.02 | 3.13 (1.84-5.31) | 2.53 × 10<sup>−5</sup> | 3.13 (1.85-5.36) | 2.53 × 10<sup>−5</sup> | NA | NA |
| rs2250378 | 12:75,628,565 | C/T | 0.41 | 0.64 (0.52-0.79) | 2.68 × 10<sup>−5</sup> | 0.58 (0.44-0.77) | 1.24 × 10<sup>−4</sup> | 0.54 (0.34-0.82) | 4.81 × 10<sup>−3</sup> |
| rs10866833 | 8:23,549,453 | C/A | 0.27 | 1.54 (1.25-1.89) | 3.93 × 10<sup>−5</sup> | 1.69 (1.29-2.22) | 1.46 × 10<sup>−4</sup> | 1.86 (1.18-2.92) | 6.65 × 10<sup>−3</sup> |
| rs10910206 | 1:233,673,927 | A/G | 0.05 | 2.26 (1.53-3.34) | 4.52 × 10<sup>−5</sup> | 2.31 (1.53-3.48) | 6.32 × 10<sup>−5</sup> | 5.75 (0.72-117.31) | 1.33 × 10<sup>−1</sup> |
| rs80268441 | 13:111,834,779 | A/G | 0.04 | 2.65 (1.63-4.32) | 9.08 × 10<sup>−5</sup> | 2.81 (1.70-4.70) | 6.12 × 10<sup>−5</sup> | 2.33 (0.09-59.23) | 5.52 × 10<sup>−1</sup> |
| rs7296048 | 12:6,409,822 | T/C | 0.05 | 1.98 (1.39-2.81) | 1.41 × 10<sup>−4</sup> | 2.00 (1.39-2.87) | 1.77 × 10<sup>−4</sup> | 4.19 (0.40-91.04) | 2.45 × 10<sup>−1</sup> |
| rs117585168 | 18:72,208,625 | T/C | 0.04 | 1.91 (1.30-2.80) | 1.01 × 10<sup>−3</sup> | 1.93 (1.29-2.88) | 1.25 × 10<sup>−3</sup> | 3.98 (0.37-86.86) | 2.64 × 10<sup>−1</sup> |

The analyses used 222 CTEPH cases and 368 controls in the discovery stage, 100 cases and 294 controls in the validation stage, and 322 cases and 662 controls in the combined analysis. All P values are two-sided and were derived from logistic regression adjusted for sex, age and the first two principal components under the model indicated in each column heading. A total of 318 variants with P < 1 × 10<sup>−3</sup> in the discovery stage were taken forward to replication; the Bonferroni-corrected threshold for these 318 variants is 1.57 × 10<sup>−4</sup>. NA = not estimable because no homozygotes for the minor allele were observed. EA/NEA = effect and non-effect allele; EAF = effect-allele frequency in the discovery-phase controls (n = 368); positions are given for GRCh37/hg19. Values in bold reached genome-wide significance (P < 5 × 10<sup>−8</sup>). OR = odds ratio; CI = confidence interval; CTEPH = Chronic thromboembolic pulmonary hypertension.

**Table 3.** Mendelian randomization analysis of circulating exposures and risk of CTEPH.

| **id.exposure** | **Exposure factor** | **MR Method** | **P-value** | **OR** | **95% CI** | **Cochran's Q** | **Cochran's Q-derived P-value** | **Global Test Derived From MR PRESSO** | **Egger_intercept** | **MR Egger Intercept-Derived P-value** |
|---|---|---|---|---|---|---|---|---|---|---|
| ebi-a-GCST90002322 | Mean corpuscular hemoglobin | MR Egger | **0.003** | 3.77 | (1.66, 8.58) | 35.722 | 0.777 | 0.773 | -0.008 | 0.811 |
|  |  | Weighted median | **0.002** | 3.72 | (1.65, 8.40) |  |  |  |  |  |
|  |  | IVW | **<0.0001** | 3.53 | (1.89, 6.59) |  |  |  |  |  |
|  |  | Weighted mode | **0.002** | 3.41 | (1.62, 7.16) |  |  |  |  |  |
| ebi-a-GCST90025955 | Apolipoprotein A1 | MR Egger | 0.129 | 2.02 | (0.82, 4.96) | 76.299 | 0.533 | 0.414 | 0.011 | 0.632 |
|  |  | Weighted median | **<0.001** | 5.48 | (2.00, 15.02) |  |  |  |  |  |
|  |  | IVW | **0.010** | 2.35 | (1.23, 4.51) |  |  |  |  |  |
|  |  | Weighted mode | **0.001** | 3.74 | (1.77, 7.93) |  |  |  |  |  |
| met-d-M_HDL_FC_pct | Free cholesterol to total lipids ratio in medium HDL | MR Egger | **0.005** | 8.44 | (2.31, 30.80) | 10.481 | 0.882 | 0.806 | -0.064 | 0.231 |
|  |  | Weighted median | **<0.001** | 6.00 | (2.12, 17.03) |  |  |  |  |  |
|  |  | IVW | **<0.001** | 4.64 | (1.90, 11.32) |  |  |  |  |  |
|  |  | Weighted mode | **0.004** | 5.50 | (2.01, 15.04) |  |  |  |  |  |
| ukb-d-30840_irnt | Bilirubin | MR Egger | 0.137 | 1.39 | (0.92, 2.09) | 21.913 | 0.405 | 0.515 | 0.028 | 0.487 |
|  |  | Weighted median | 0.064 | 1.42 | (0.98, 2.07) |  |  |  |  |  |
|  |  | IVW | **0.048** | 1.46 | (1.00, 2.14) |  |  |  |  |  |
|  |  | Weighted mode | **0.034** | 1.53 | (1.06, 2.20) |  |  |  |  |  |

Exposure identifiers and trait definitions correspond to the source genome-wide association studies deposited in OpenGWAS: ebi-a-GCST90002322 (mean corpuscular hemoglobin), ebi-a-GCST90025955 (apolipoprotein A1), met-d-M\_HDL\_FC\_pct (free cholesterol to total lipids ratio in medium HDL) and ukb-d-30840\_irnt (total bilirubin). P values in bold are < 0.05. Effect estimates are expressed per unit increase in the genetically predicted exposure as scaled in the corresponding source GWAS. The number of instruments was 44 for MCH, 79 for apolipoprotein A1, 18 for the HDL free cholesterol ratio and 22 for bilirubin; because every instrument was selected at P < 5 × 10<sup>−8</sup>, each had an F statistic above 29.7, so weak-instrument bias is unlikely to explain these estimates. The outcome was the discovery-phase CTEPH GWAS described in the text (222 cases and 368 controls, Han Chinese). IVW = inverse variance weighted; OR = odds ratio; CI = confidence interval.

### ABO Blood Group and CTEPH Risk

Because rs657152 is intronic and in tight linkage disequilibrium with the O allele, we asked whether the association reflected the O/non-O blood group polymorphism. rs8176719, the single-base deletion in exon 6 of *ABO* that defines the O allele, was genotyped directly in the discovery phase, and the genotype counts and model-based estimates are given in Table 4. The non-O allele was more frequent in cases than in controls (0.538 vs 0.448), and each non-O allele was associated with higher odds of CTEPH (OR 1.44, 95% CI 1.13-1.83, P = 0.0028; 589 individuals). Carriage of at least one non-O allele was associated with an OR of 1.59 (95% CI 1.08-2.36, P = 0.020) relative to O/O, and the O/O genotype was correspondingly less frequent among cases than among controls (21.2% vs 30.0%). The estimate for rs657152 was almost identical (OR 1.48 per A allele, 95% CI 1.17-1.88, P = 1.2 × 10⁻³; 590 individuals). The two variants were in near-complete linkage disequilibrium (r = 0.97, r^2^ = 0.94), and when both were entered in the same model neither retained a significant effect (P = 0.62 for rs8176719 and P = 0.23 for rs657152), consistent with a single underlying signal. The additive estimate was consistent in direction across the two discovery batches (rs657152: OR 1.74, P = 0.0074 and OR 1.38, P = 0.034; rs8176719: OR 1.68, P = 0.013 and OR 1.35, P = 0.048), and control genotypes were in Hardy-Weinberg equilibrium (P = 0.71 for rs8176719 and P = 0.88 for rs657152). In the validation phase the additive estimate for rs657152 was directionally consistent and exceeded the Bonferroni-corrected threshold (OR 2.08, 95% CI 1.48-2.94, P = 2.9 × 10^−5^), with confidence intervals overlapping those of the discovery phase; rs8176719 was not directly genotyped on the Affymetrix array, but its imputed dosage gave a consistent estimate (OR 1.93, 95% CI 1.37-2.72, P = 1.9 × 10^−4^) (Table 4).

**Table 4.**
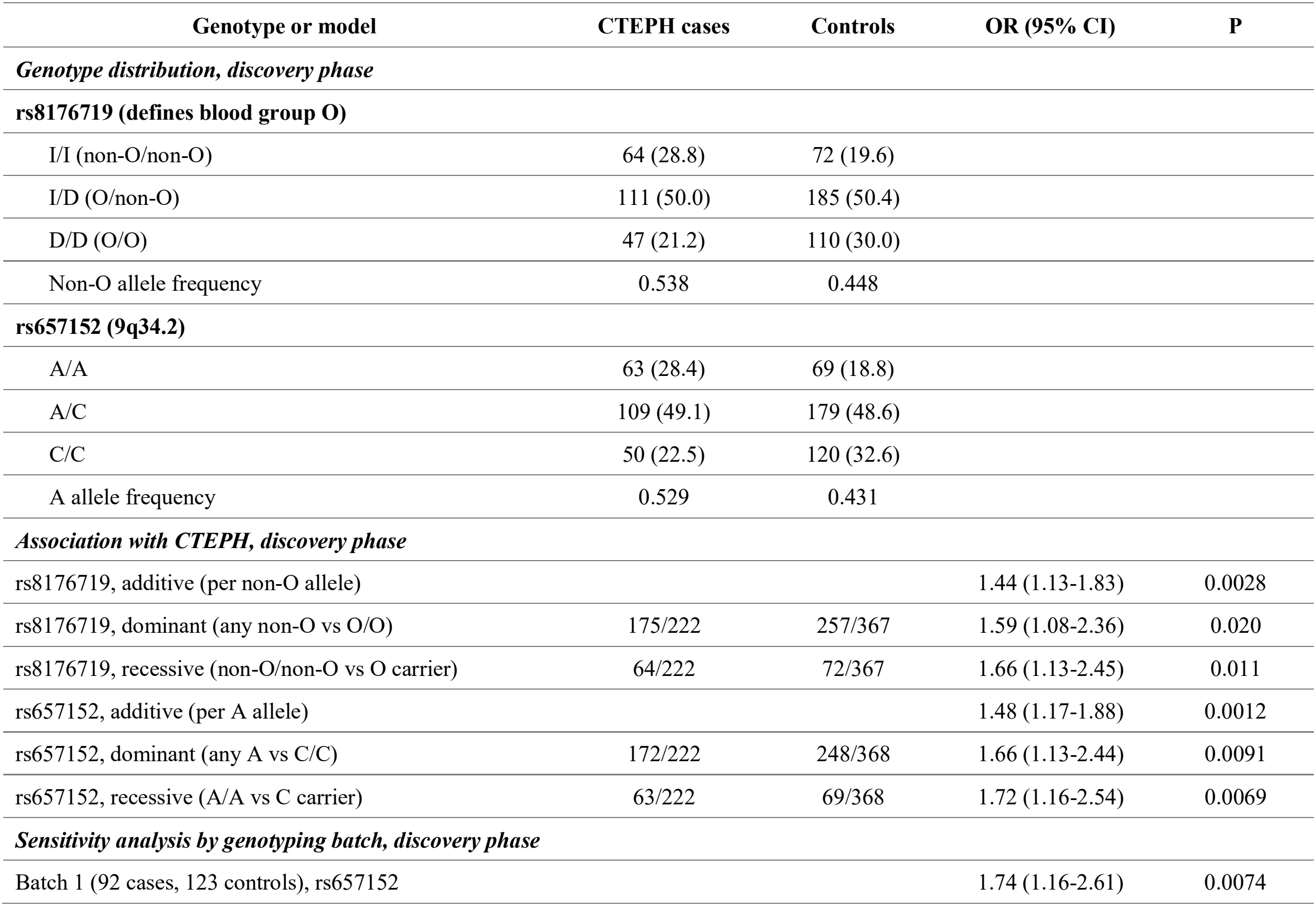
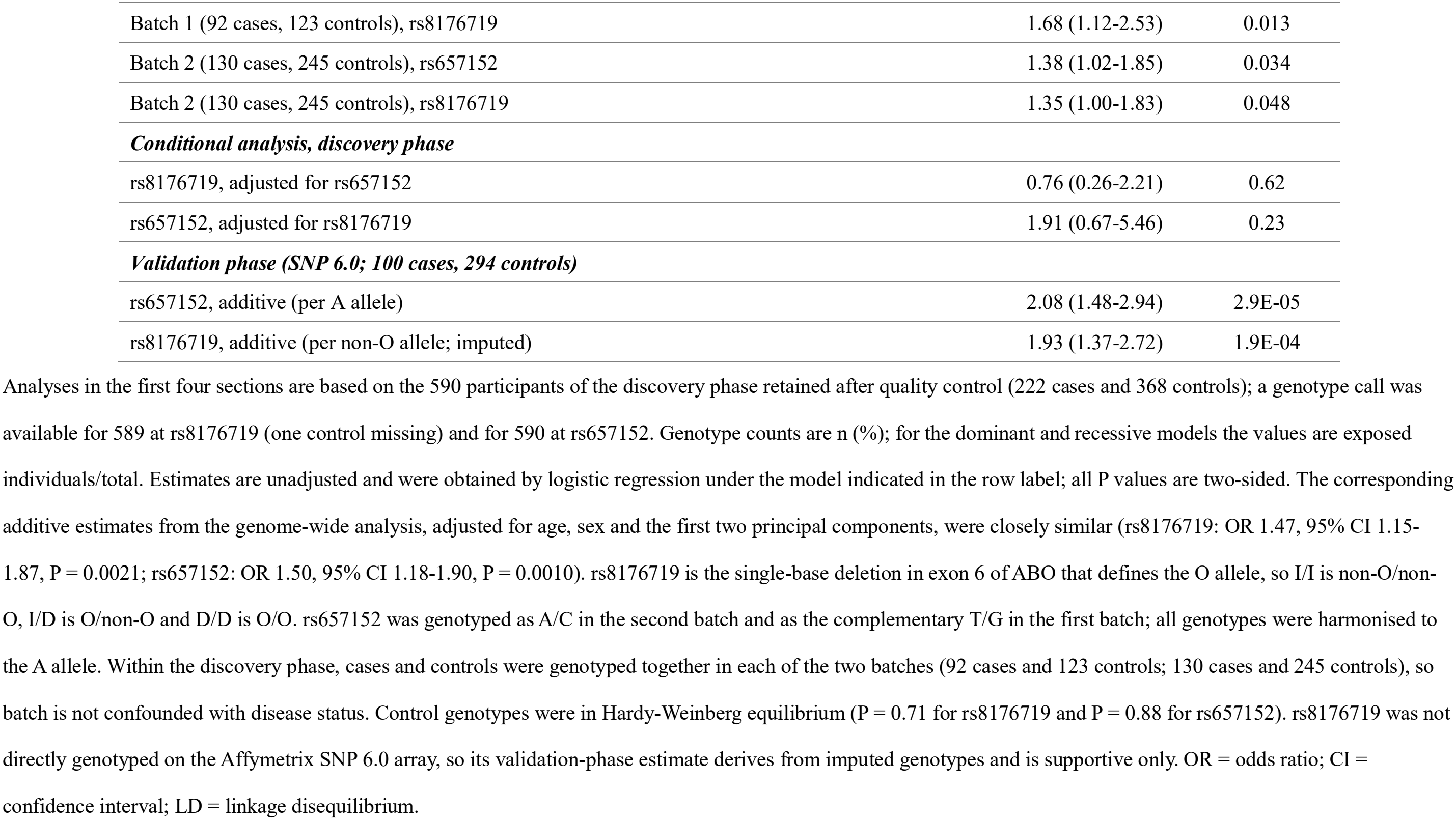
ABO blood group genotypes, association models and phase-specific estimates.

### Exposure factors associated with CTEPH

In a two-sample MR analysis, we examined four circulating exposures in relation to CTEPH (Table 3); the design is summarized in Figure 4, and estimates for all four exposures are shown in Supplemental Figure S2. Genetically predicted higher mean corpuscular hemoglobin (MCH) was consistently associated with higher CTEPH risk across methods. The inverse-variance weighted (IVW) method, prespecified as the primary analysis, indicated that each unit increase in genetically predicted MCH was associated with an OR of 3.53 for CTEPH (95% CI 1.89-6.59, P < 0.0001). Similarly, each unit increase in the genetically predicted free cholesterol to total lipids ratio in medium HDL was associated with a 4.64-fold higher risk of CTEPH (95% CI 1.90-11.32, P = 0.0007), and each unit increase in genetically predicted apolipoprotein A1 with a 2.35-fold higher risk (95% CI 1.23-4.51, P = 0.0098). For total bilirubin, an end product of heme catabolism, the IVW estimate was positive but imprecise (OR 1.46, 95% CI 1.00-2.14, P = 0.048), with a lower confidence limit close to unity; this result should therefore be regarded as suggestive only.

**Figure 4.**
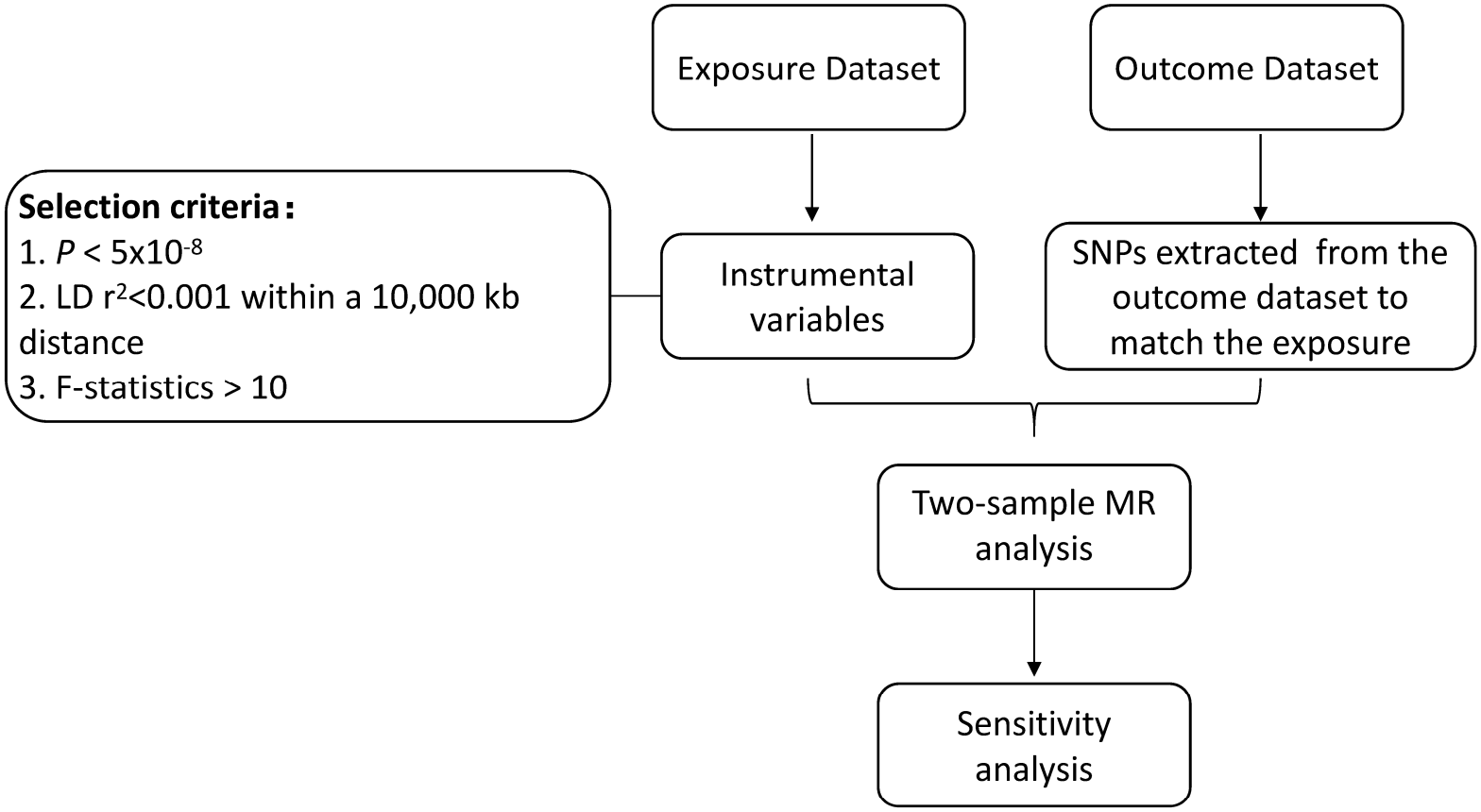
Flowchart of the two-sample Mendelian randomization analysis. Instrumental variables were selected at P < 5 × 10⁻⁸, clumped for linkage disequilibrium (r² < 0.001 within 10,000 kb) and restricted to variants with F > 10. LD = linkage disequilibrium; MR = Mendelian randomization.

For MCH, apolipoprotein A1 and the HDL free cholesterol ratio, estimates were concordant in direction across the weighted median, weighted mode and MR-Egger methods (Table 3, Figure 5); for bilirubin all estimates lay above unity, but only the inverse-variance weighted and weighted-mode estimates reached nominal significance (P = 0.048 and P = 0.034). Sensitivity analyses provided no evidence of heterogeneity or horizontal pleiotropy: Cochran’s Q test showed no significant heterogeneity for any exposure, and neither the MR-Egger intercept nor the MR-PRESSO global test indicated horizontal pleiotropy (Table 3). After Bonferroni correction for the four exposures tested (α = 0.0125), MCH, the HDL free cholesterol ratio and apolipoprotein A1 remained significant, whereas bilirubin did not.

**Figure 5.**
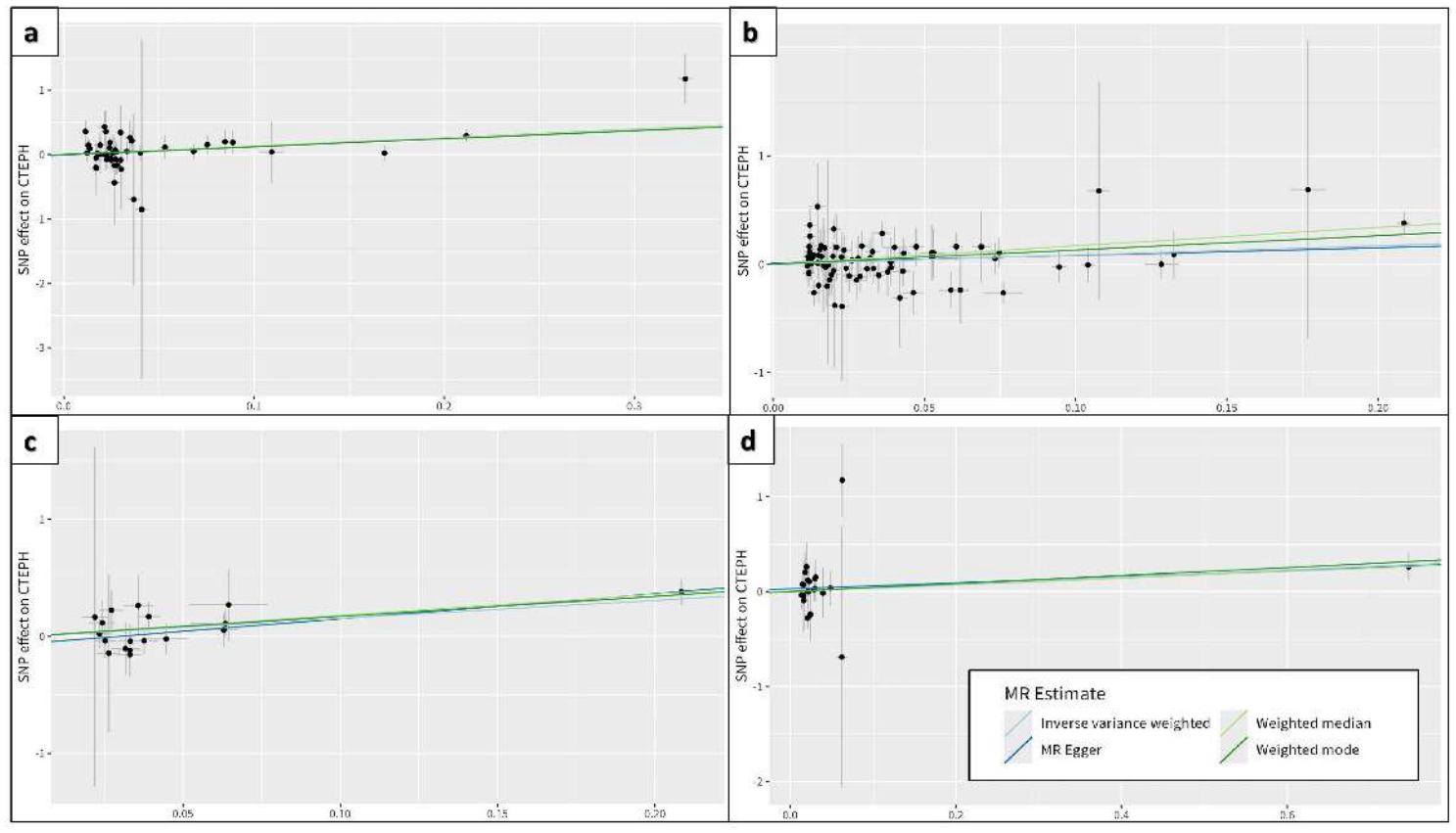
Scatter plots of the Mendelian randomization analysis for the four exposures studied. a) The SNP effect on Mean corpuscular hemoglobin (id: ebi-a-GCST90002322); b) The SNP effect on Apolipoprotein A1 levels (id: ebi-a-GCST90025955); c) The SNP effect on Free cholesterol to total lipids ratio in medium HDL (id: met-d-M_HDL_FC_pct); d) The SNP effect on Total bilirubin (id: ukb-d-30840_irnt).

## DISCUSSION

CTEPH is a complex disease whose genetic basis remains poorly characterized, particularly in Han Chinese populations. In this two-stage case-control study, we replicated the association of the ABO locus with CTEPH in an East Asian population and show that it is explained by the O/non-O blood group polymorphism rather than by the index variant itself: each non-O allele was associated with an approximately 45% increase in the odds of CTEPH, and the two variants gave indistinguishable estimates, with the deletion as the functional variant. The *PIK3AP1* signal and the MR estimates for circulating traits were considerably weaker and should be regarded as hypothesis-generating. The principal contribution of this work is therefore to place blood group, rather than a tagging variant, at the centre of the genetic architecture of CTEPH in East Asians, and to show that this architecture is reproducible: the *ABO* signal emerged from an unbiased survey of 743,722 variants in a cohort independent of the previously reported East Asian genome-wide dataset, agrees with that dataset at the locus level, and extends the exposure from a tag to the O/non-O polymorphism itself.

Recently, a large-scale GWAS of 1,907 European CTEPH cases and 10,363 European controls established the fullest genetic architecture of CTEPH to date^6^. It placed *FGG*, *ABO*, *HLA-DRA*, *TSPAN15*, *F2*, *SLC44A2* and *F11* among the susceptibility loci, and linkage disequilibrium score regression placed CTEPH closer to pulmonary thromboembolism than to idiopathic pulmonary arterial hypertension. We examined these loci in Han Chinese, and *ABO* was the only one we could replicate. Failure to replicate *FGG*, *HLA-DRA*, *TSPAN15*, *F2*, *SLC44A2* and *F11* is not unexpected, because their effects are smaller than at *ABO*, and because their allele frequencies differ between East Asian and European populations.

The only other genome-wide study of CTEPH in East Asians reached the same locus by a different route. In a whole-genome-sequencing analysis of 712 Chinese patients and 2,952 controls, genome-wide significant associations were reported at *ABO* (rs676996) and *FGG* (rs7681423) among patients with prior VTE, and no consistent signal was found among those without^7^. Two differences from the present study deserve comment. First, our cohort was not stratified by history of VTE, and the *ABO* association was present across the combined sample; whether this reflects differences in case mix, the limited size of the VTE-negative subgroup in that analysis, or a genuine difference in genetic architecture cannot be settled with the data available, and the question would be best addressed by analysing the two datasets under a common stratification. Second, that analysis reported tagging variants only and did not test whether the signal at *ABO* is attributable to the O allele; the present study indicates that it is, which matters because blood group is already recorded in every patient’s chart whereas a genotype is not. None of the loci reported in that analysis lies in the *PIK3AP1* region, so the *PIK3AP1* signal is, on present evidence, the only finding in this study that is not a replication. Taken together, the two datasets establish *ABO* as the principal susceptibility locus for CTEPH in East Asian populations and argue that the exposure should be described as blood group rather than as rs657152, rs676996 or any other tagging variant.

In the present study, rs657152 was associated with CTEPH in Han Chinese, consistent with the European GWAS of CTEPH, in which the strongest association was the intronic variant rs687289. The additional observation is that the signal does not arise from the intronic variant itself: rs657152 is in near-complete linkage disequilibrium with the O-allele deletion rs8176719 (r = 0.97), the two variants yielded almost identical estimates, and neither remained significant when both were included in the same model. The association is therefore best described as an effect of blood group, with non-O individuals at approximately 60% higher odds of CTEPH than O/O individuals (OR 1.59, 95% CI 1.08-2.36). The mechanism is well established outside CTEPH. The ABO glycosyltransferase determines the terminal carbohydrate epitopes of VWF and hence its clearance from the circulation; individuals of blood group O have approximately 25% lower plasma VWF and correspondingly lower FVIII than non-O individuals, and this difference accounts for a substantial part of the association between ABO and venous thrombosis^8,9,13^. The same axis is directly relevant to CTEPH, in which plasma VWF is elevated and ADAMTS13 reduced^27^, and in which VWF of both endothelial and platelet origin contributes to platelet adhesion and thrombus formation^28^; ADAMTS13 lies within 200 kb of ABO at 9q34.2. rs657152 has additionally been associated with VTE risk in African Americans^29^, with plasma fibrinogen, FVII, FVIII and VWF^30^, with coagulation factor XII in the elderly^31^, with serum thyroid-stimulating hormone^32^ and with thyroid function^33^—all established or suspected risk factors for CTEPH^19^—and *ABO* has repeatedly been identified as a VTE locus in GWAS of European populations^34,35^. In East Asians, however, the structure of the locus differs: rs1053878-A is in complete positive linkage disequilibrium with rs2519093-T, so that the A1.2 haplotype is common and A2 is rare, and the variants used to tag A2 in European studies do not tag it in East Asians. In a haplotype-resolved analysis of 1,576 Chinese patients with venous thromboembolism and 17,535 controls, all non-O1 haplotypes were associated with risk to a homogeneous degree (OR approximately 1.40; P = 0.90 for heterogeneity across haplotypes), which supports reducing the exposure to O versus non-O, as we have done here^36^. Our data indicate that this axis operates in CTEPH in Han Chinese, and that the appropriate exposure variable for future studies is blood group itself rather than any single tagging variant.

Additionally, we identified a variant in the intron of *PIK3AP1*, rs7906662, that was associated with lower odds of CTEPH in the combined analysis. *PIK3AP1* encodes a docking protein required for B-cell receptor- and Toll-like receptor-mediated activation of phosphoinositide 3-kinase (PI3K). Among class I PI3K isoforms, PI3Kβ is the most important for platelet function and thrombosis^26^, PtdIns(3,4,5)P3 and its effector AKT are implicated in platelet thrombus formation^37,38^, and platelet-derived microparticles are elevated in patients with CTEPH^39^; platelets also direct leukocyte recruitment to inflamed tissue^40^, a process that may promote in situ thrombosis. A variant that reduces PI3K signalling in platelets is therefore a biologically plausible protective allele, but the result must be interpreted with caution: the variant was selected from among 318 candidates, it reached P < 5 × 10⁻⁸ only under the dominant model and only in the combined analysis, and its validation-phase estimate was only nominally significant (P = 0.027). We therefore report it as a candidate locus requiring replication.

The reported dysregulation of the ADAMTS13-VWF axis in CTEPH concerns the plasma concentrations of the two proteins^27^, which we did not measure; our genetic data neither confirm nor contradict it, and the signal we identify at 9q34.2 maps to ABO rather than to ADAMTS13. Taken together, the two loci we report do not define separate pathways: *ABO* determines the VWF-FVIII axis and hence the thrombotic propensity of the pulmonary vascular bed, whereas *PIK3AP1*, if confirmed, would act downstream in platelet and inflammatory signaling. Functional studies—platelet aggregation and VWF-ADAMTS13 assays in genotyped patients, together with measurement of plasma VWF and FVIII according to blood group—will be required to test this hierarchy.

In the MR analysis, genetically predicted MCH, the HDL free cholesterol ratio and apolipoprotein A1 were associated with CTEPH risk, and the estimate for bilirubin was positive but imprecise. In clinical practice, elevated hemoglobin is conventionally regarded as a consequence of chronic hypoxemia in CTEPH rather than a cause. The exposure analysed here, however, was MCH, an index of the hemoglobin content of individual erythrocytes rather than of the circulating hemoglobin concentration, so a positive association raises the possibility that erythrocyte hemoglobin handling contributes to susceptibility rather than merely reflecting it. A Korean registry study found higher hemoglobin to be associated with increased mortality in CTEPH (relative risk 1.52, 95% CI 1.05-2.18)^41^, and a genetic study in East Asians reported that genetically predicted higher hemoglobin was associated with an increased risk of VTE (OR 2.38, 95% CI 1.13-5.01)^42^; both used hemoglobin concentration rather than MCH, so the findings are related but not directly comparable. Because MCH and hemoglobin concentration are correlated but not interchangeable, these estimates should be regarded as hypothesis-generating.

Few genetic studies have examined lipoprotein traits in CTEPH, and the observational reports are difficult to reconcile: one study reported correlations of total cholesterol with right atrial area and with the 6-minute walk distance^43^, whereas a Korean study found lower total cholesterol to be associated with higher mortality^41^. The exposure analysed here was, moreover, the free cholesterol to total lipids ratio in medium HDL—a measure of composition rather than of total cholesterol—so the observations address different traits. The positive association of genetically predicted apolipoprotein A1 with CTEPH is more difficult to reconcile with the conventional view that apolipoprotein A1 is protective, and may indicate that a property of HDL particles other than their cholesterol content is the relevant exposure. Both lipoprotein estimates require replication.

In our analysis, genetically predicted total bilirubin showed a modest positive association with CTEPH (OR 1.46, 95% CI 1.00-2.14, P = 0.048). Because the estimate did not survive correction for the four exposures tested, we regard this observation as hypothesis-generating rather than established. It runs counter to the conventional interpretation of bilirubin as a protective antioxidant and anti-inflammatory molecule^44,45^, although in clinical practice bilirubin is used chiefly as a marker of right heart failure and disease severity rather than as a causal factor^46,47^. The most parsimonious explanation is that the instruments for bilirubin tag variation in hepatic function or in heme catabolism rather than a direct effect of bilirubin itself, and that the present estimate is too imprecise to distinguish these possibilities. We therefore do not interpret it further.

Finally, the two components of this study—the association analysis and the MR analysis—should be read as complementary rather than as a single causal chain, because the loci that reached significance in the association analysis (*ABO*, and possibly *PIK3AP1*) are not the loci that instrument the circulating traits examined by MR. Establishing whether blood group, erythrocyte indices and lipoprotein composition act in sequence will require a prospective study beginning at the time of acute pulmonary embolism, in which genotypes, plasma VWF and FVIII, blood counts and lipoproteins are measured at baseline and incident CTEPH is ascertained during follow-up. Our group is enrolling such a cohort.

These findings also carry a practical consequence that does not depend on genotyping. ABO blood group is determined routinely and is already part of the medical record of essentially every patient at the time of pulmonary embolism; it requires no additional assay, no additional cost and no additional workflow. Non-O status could therefore be used at once, alongside echocardiographic and biomarker surveillance, to identify the patients in whom the probability of subsequent CTEPH is higher and in whom follow-up should be more intensive. Whether this stratification improves the detection of CTEPH after pulmonary embolism is a question for a prospective study, but the variable needed to test it is already recorded.

Our study has several limitations. First, the sample was sized by genotyping capacity rather than by a power target. With 222 cases, 368 controls and a Bonferroni-corrected α of 1.57 × 10^−4^, it had 80% power to detect an OR of approximately 1.8 for an allele with a frequency of 0.45 — the size of the effect observed at ABO — but not the smaller effects reported at the other European loci, so their non-replication is not evidence against them; the ABO effect was large enough to be recovered in both phases despite this constraint. Because variants were selected at a permissive threshold, the combined-stage P values are not genome-wide significant in the strict sense; given the low incidence of CTEPH, however, genome-wide data in Han Chinese remain limited to this study and one other^7^, and replication in a larger sample is still required. Second, the cross-sectional design precludes causal inference, and controls were volunteers not screened for subclinical pulmonary vascular disease. Third, the validation phase used a different array and imputed genotypes; per-variant imputation quality was not retained and rs8176719 was not directly typed, so validation estimates are reported as supportive and the primary analysis rests on directly genotyped variants. The higher validation-phase estimate for rs657152 (OR 2.08 vs 1.48) may reflect its smaller size, the platform change, and the excess of male controls that arose once the SNP 6.0 array was discontinued, so that sex matching in that phase could not be completed; sex was adjusted for in all models, but residual confounding by sex cannot be excluded. Fourth, the MR estimates rest on the assumptions of relevance, independence and exclusion restriction; all four exposures were instrumented from European-ancestry GWAS while the outcome was Han Chinese, and bidirectional MR was not performed, so reverse causation cannot be excluded, particularly for MCH and bilirubin; the estimates are also large per unit of the scaled exposure and should be read as directional rather than quantitative. Sensitivity analyses found no evidence of heterogeneity or horizontal pleiotropy, but pathway pleiotropy cannot be excluded. Fifth, blood group was inferred from genotype rather than determined serologically; although rs8176719 defines the O allele with high accuracy, rare non-deletional O alleles and subgroup A and B variants were not resolved, and functional confirmation of the molecular role of the identified loci is still lacking. Finally, the findings come from a single centre and from patients referred for right heart catheterisation, and therefore describe the severe end of the spectrum; because the allele frequency of rs8176719 and the distribution of blood groups vary between ancestries, the size of the estimates should not be transferred directly to other populations, although their direction agrees with European and East Asian data and blood group, unlike a genotype, is recorded wherever the proposal could be tested. These limitations qualify, but do not invalidate, the central observation, which rests on a direct genotype-blood group comparison within a single platform and a single phase.

In summary, in our two-stage genome-wide association study of CTEPH in Han Chinese — the second genome-wide dataset from East Asia, and, to our knowledge, the first to resolve the ABO signal to the O/non-O polymorphism — the ABO locus was associated with disease, and this association was attributable to the O/non-O blood group polymorphism: non-O individuals had approximately 60% higher odds of CTEPH than O/O individuals. A *PIK3AP1* variant was associated with CTEPH in the combined analysis but requires replication, and MR provided genetic support for a role of erythrocyte hemoglobin content, HDL composition and apolipoprotein A1 in disease risk. These findings place blood group within the genetic architecture of CTEPH, identify a shared determinant of venous thromboembolic disease across ancestries, and provide a rationale for including blood group in risk stratification after pulmonary embolism.

## ACKNOWLEDGMENTS

The authors thank Fengyun Li, Chengxiang Du and Xiao Sun of the MedaTalk Statistical Group for their assistance in statistical analysis, which was provided without financial compensation.

## DATA AVAILABILITY STATEMENT

The genotype data and summary statistics generated in this study have been deposited in the National Genomics Data Center (NGDC), Beijing Institute of Genomics, Chinese Academy of Sciences, under accession No. PRJCA014898, and will be made publicly available at https://ngdc.cncb.ac.cn/bioproject/browse/PRJCA014898 upon publication; access for editors and reviewers is available from the corresponding author while the record is under embargo. De-identified participant-level clinical and genetic data are available from the corresponding author (Yuanhua Yang, MD) upon reasonable request, subject to approval by the Ethical Committees of Beijing Chao-Yang Hospital, Capital Medical University, and a signed data use agreement. Data are withheld only to protect participant privacy and to comply with the conditions of the original ethics approval. All other data supporting the findings of this study are contained within the article and its Supplemental Material.

## AUTHOR CONTRIBUTIONS

S. Yang and Y. Yang conceived and designed the study. S. Yang, X. Chen, J. Liu, R. Miao, X. Zhang, J. Gong, Y. Li, J. Wang and X. Guo contributed to the provision of study materials or patients. X. Chen, X. Yue, J. Liu and X. Zhang collected and assembled the data. X. Yue, J. Liu, K. Zhai and H. Jia performed the statistical analysis. S. Yang, X. Chen and X. Yue drafted the manuscript. S. Yang, H. Jia and X. Chen critically revised the manuscript. S. Yang and Y. Yang finalized the manuscript. All authors approved the final version and are accountable for all aspects of the work.

## USE OF ARTIFICIAL INTELLIGENCE

Generative artificial-intelligence tools were used solely to improve the English language and readability of the manuscript. They were not used to generate data, analyses, figures or interpretations, and the authors have reviewed and edited all text and take full responsibility for the content of the publication.

## Nonstandard Abbreviations and Acronyms

6MWD: 6-minute walking distance
ADAMTS13: a disintegrin and metalloproteinase with thrombospondin type 1 motif, member 13
ApoA1: apolipoprotein A1
CI: confidence interval
CTEPH: chronic thromboembolic pulmonary hypertension
FVIII: factor VIII
GWAS: genome-wide association study
HDL: high-density lipoprotein
IVW: inverse-variance weighted
LD: linkage disequilibrium
MAF: minor allele frequency
MCH: mean corpuscular hemoglobin
MR: Mendelian randomization
MR-PRESSO: Mendelian randomization pleiotropy residual sum and outlier OR odds ratio
PCA: principal component analysis
PI3K: phosphoinositide 3-kinase
PIK3AP1: phosphoinositide-3-kinase adaptor protein 1
SNP: single-nucleotide polymorphism
VTE: venous thromboembolism
VWF: von Willebrand factor

